# Complementary Vascular and Angiogenic Biomarker Pathways in Early- and Late-Onset Severe Preeclampsia: A Prospective Case-Control Comparison of Angiotensinogen/Vasorin and sFlt-1/PlGF

**DOI:** 10.64898/2026.12.27.26371550

**Authors:** Saravanakumar Murugesan, Lakshmi Saravanakumar, Mark F. Powell, Adam B. Sturdivant, Rachel G. Sinkey, Michelle D. Tubinis, Teshi Kaushik, Jihong Liu, Alan N. Tita, Tamas Jilling, Dan E. Berkowitz

**Author notes:** **Corresponding Authors: Dan E. Berkowitz, MD:** Department of Anesthesiology and Perioperative Medicine, School of Medicine, The University of Alabama at Birmingham, Birmingham, AL., **Tamas Jilling, MD:** Department of Environmental Health Sciences, Arnold School of Public Health, University of South Carolina, Columbia, SC 29208, USA., **Saravanakumar Murugesan, PhD:** Department of Anesthesiology and Perioperative Medicine, School of Medicine, The University of Alabama at Birmingham, Birmingham, AL. **Clinical Trial Registration:** ClinicalTrials.gov Identifier: NCT04154332 (Registered prior to enrollment on October 24, 2019; posted November 6, 2019). The authors report no conflict of interest.

## Abstract

**BACKGROUND:** Severe preeclampsia (sPE) is a life-threatening hypertensive disorder of pregnancy. Although the Food and Drug Administration-approved soluble fms-like tyrosine kinase-1 to placental growth factor (sFlt-1/PlGF) ratio provides high negative predictive value (NPV) for ruling out disease, its positive predictive value (PPV) remains suboptimal.

**OBJECTIVE:** To evaluate the diagnostic accuracy of novel vascular biomarkers vasorin (VASN) and angiotensinogen (AGT) and their ratio (AGT/VASN) relative to sFlt-1, PlGF, and sFlt-1/PlGF across early- and late-onset sPE, and to determine whether multi-marker machine learning (ML) improves diagnostic precision.

**STUDY DESIGN:** This prospective case-control study evaluated 79 singleton pregnancies admitted for delivery (50 sPE, 29 normotensive pregnant [NTP] controls), stratified into early-onset (<34 weeks: 19 sPE, 13 NTP) and late-onset (≥34 weeks: 25 sPE, 16 NTP) cohorts (*n* = 73; complete demographic abstraction *n* = 72). Plasma VASN, AGT, sFlt-1, and PlGF were quantified by immunoassay. Accuracy was evaluated via Receiver Operating Characteristic (ROC) curves, Youden’s Index, body mass index (BMI) regressions, and multivariable adjustment. Logistic Regression (LR), Random Forest, and Support Vector Machine (SVM) classifiers were validated via stratified 5-fold cross-validation and recursive feature elimination (RFECV) at 5% prevalence.

**RESULTS:** Maternal age, gestational age, and race were similar between groups (*P* >.05). Although BMI was higher in sPE (*P* <.0001), no biomarker correlated with BMI within either group (*P* >.08). Plasma VASN decreased while AGT increased in sPE (*P* <.0001), remaining significant across early- and late-onset strata (*P* ≤.0022). Individual biomarkers yielded Areas Under the Curve (AUCs) of 0.790–0.852. AGT/VASN achieved an AUC of 0.880 (80.0% sensitivity, 86.2% specificity, PPV 0.234, NPV 0.988), comparable to sFlt-1/PlGF (AUC 0.899, 82.0% sensitivity, 86.2% specificity, PPV 0.238, NPV 0.989; DeLong *P* =.331). Both log_10_(AGT/VASN) (adjusted odds ratio [aOR] = 8.05, *P* =.002) and log_10_(sFlt-1/PlGF) (aOR = 7.06, *P* =.003) predicted sPE independently of clinical covariates. RFECV-refined LR and SVM elevated AUC to 0.947 and 0.948 (92.0% sensitivity, 89.7% specificity, PPV 0.319, NPV 0.995; SVM DeLong *P* =.043).

**CONCLUSION:** Plasma AGT/VASN provides BMI-independent diagnostic accuracy comparable to sFlt-1/PlGF across early- and late-onset sPE. Integrating both pathways via parsimonious ML substantially improves PPV and clinical utility, supporting prospective longitudinal validation.

**AJOG at a Glance:** *Why was this study conducted?:* To determine whether incorporating novel maternal vascular and renin-angiotensin biomarkers (vasorin [VASN] and angiotensinogen [AGT]) alongside established angiogenic markers (sFlt-1and PlGF) in supervised machine learning models improves diagnostic precision and positive predictive value (PPV) for severe preeclampsia (sPE).

*Key findings:* The novel AGT/VASN ratio achieved an Area Under the Curve (AUC) of 0.880 (80.0% sensitivity, 86.2% specificity, PPV 0.234, negative predictive value [NPV] 0.988 at 5% prevalence), performing comparably to the FDA-approved sFlt-1/PlGF ratio (AUC 0.899, 82.0% sensitivity, 86.2% specificity, PPV 0.238, NPV 0.989) independently of maternal BMI across both early- and late-onset disease. Integrating both biomarker pathways via feature-selected Logistic Regression and Support Vector Machine models elevated diagnostic accuracy to AUCs of 0.947 and 0.948, achieving 92.0% sensitivity, 89.7% specificity, PPV 0.319 (a 34% relative gain over sFlt-1/PlGF alone), and NPV 0.995.

*What does this add to what is known?:* Combining complementary vascular remodeling (VASN) and hypertensive renin-angiotensin (AGT) markers with placental angiogenic factors in parsimonious machine learning algorithms overcomes the low-PPV ceiling of single-ratio testing while remaining robust against confounding by maternal obesity.

## Introduction

Preeclampsia is a serious pregnancy-specific multisystem hypertensive disorder that affects 5% to 8% of pregnant women worldwide.^1,2^ Among its clinical phenotypes, severe preeclampsia (sPE) is particularly concerning, contributing substantially to acute maternal cerebrovascular and metabolic complications, placental abruption, and iatrogenic premature births, as well as long-term cardiovascular and neurodevelopmental risks to both mother and child.^2–4^ Although the exact etiology remains incompletely defined, substantial evidence supports a two-stage pathophysiological model: incomplete trophoblastic remodeling of uterine spiral arteries during early gestation leading to chronic uteroplacental ischemia, followed by systemic release of syncytiotrophoblast-derived anti-angiogenic and vasoactive factors that provoke widespread maternal endothelial dysfunction.^5–8^

Current clinical diagnosis of sPE relies primarily on conventional clinical signs, such as serial blood pressure monitoring, paired with end-organ laboratory assessments including proteinuria, serum creatinine, hepatic transaminases, and platelet counts. Although the recently Food and Drug Administration (FDA)-approved soluble fms-like tyrosine kinase-1 (sFlt-1) to placental growth factor (PlGF) ratio provides a biological adjunct that is highly effective for short-term rule-out (high negative predictive value [NPV]), its specificity and positive predictive value (PPV) for ruling in severe disease remain suboptimal.^9–11^ Consequently, current clinical guidance from the American College of Obstetricians and Gynecologists (ACOG) recommends that the sFlt-1/PlGF ratio be utilized strictly as a supplementary tool alongside standard clinical evaluation.^12^ This diagnostic gap underscores the critical need for novel maternal vascular biomarkers capable of capturing complementary non-angiogenic pathways, as well as multi-marker computational frameworks such as machine learning (ML).^13,14^

Vasorin (VASN), a hypoxia-regulated transmembrane and secreted glycoprotein that modulates transforming growth factor-beta (TGF-β) signaling, has recently emerged as an essential regulator of vascular wall homeostasis.^15–18^ As we previously demonstrated, VASN exerts a protective effect on vascular endothelium, and its marked downregulation is a hallmark of the vascular stress observed in preeclampsia.^19,20^ Whereas VASN reflects vascular structural remodeling and hypoxic adaptation, the clinical progression to sPE is concurrently propelled by systemic vasopressor cascades, chief among them dysregulation of the renin-angiotensin-aldosterone system (RAAS), which governs vascular tone and volume homeostasis in normal and preeclamptic pregnancy.^21–23^ Notably, we recently showed that VASN is significantly decreased while angiotensinogen (AGT) is significantly elevated in circulating extracellular vesicles isolated from both women with sPE and murine preeclampsia models.^19,20^ Because VASN and AGT reflect distinct yet intersecting axes of maternal vascular integrity and RAAS activation, their ratio (AGT/VASN) represents a biologically grounded candidate to complement sFlt-1/PlGF.

As multi-pathway biomarker panels expand, multivariable statistical and ML frameworks offer a principled approach to integrate correlated ratios and individual protein measurements while rigorously cross-validating generalizability and guarding against overfitting.^13,14,24–26^ In this study, we evaluated the diagnostic accuracy of circulating plasma VASN, AGT, and the AGT/VASN ratio side-by-side with sFlt-1, PlGF, and sFlt-1/PlGF across early-onset (<34 weeks) and late-onset (≥34 weeks) sPE phenotypes. We hypothesized that AGT/VASN, which indexes maternal vascular and renin–angiotensin stress rather than placental angiogenic imbalance, would discriminate sPE comparably to sFlt-1/PlGF and would carry information not captured by the angiogenic ratio, such that a combined model would improve specificity, and positive predictive value.

## Materials and methods

### Study design and study population

This prospective case-control study was reviewed and approved by the University of Alabama at Birmingham (UAB) Institutional Review Board (IRB-300004235), and written informed consent was obtained from all participants. The study was registered prior to patient enrollment on October 24, 2019, at ClinicalTrials.gov (NCT04154332; Principal Investigator: Mark F. Powell, posted November 6, 2019). Recruitment was conducted on the UAB Labor and Delivery unit among singleton pregnant women aged ≥18 years admitted for delivery, including scheduled cesarean delivery, induction of labor, or active labor.

Participants were enrolled into two clinical groups: (1) confirmed sPE and (2) normotensive pregnant (NTP) controls. Inclusion criteria for the sPE group followed ACOG diagnostic definitions for preeclampsia with severe features after 20 weeks of gestation: (a) systolic blood pressure ≥160 mmHg or diastolic blood pressure ≥110 mmHg accompanied by proteinuria ≥300 mg/24 hours or spot urine protein-to-creatinine ratio ≥0.3 mg/mg; or (b) severe-range blood pressure (≥160/110 mmHg) accompanied by one or more severe end-organ features: thrombocytopenia (platelet count <100 × 10^9^/L), hepatic transaminases (AST or ALT) elevated to twice the upper limit of normal, renal insufficiency (serum creatinine >1.1 mg/dL or doubling from baseline), pulmonary edema, or new-onset cerebral or visual symptoms.^27^ Inclusion criteria for NTP controls were singleton gestation aged ≥18 years without chronic hypertension or pregnancy-associated hypertensive disorders. Following informed consent and before delivery, 10 mL of maternal peripheral venous blood was collected into K_2_-EDTA anticoagulant tubes, drawn alongside routine intrapartum laboratory bloodwork during vaginal delivery admissions or immediately following neuraxial blockade prior to cesarean section, and centrifuged at 3,000 × *g* for 20 minutes. Clarified plasma aliquots (alongside protease-inhibitor-treated urine centrifuged at 1,600 × *g* for 10 minutes) were stored at −80°C until batch immunoassay quantification.

## Biomarker measurements

### Enzyme-Linked Immunosorbent Assay (ELISA)

Plasma concentrations of VASN and AGT were quantified using commercial DuoSet ELISA kits (R&D Systems, Minneapolis, MN; Cat. No. DY265 and MAB2140) according to manufacturer protocols and as previously described.^28^ Briefly, 96-well microplates were coated overnight at room temperature with capture antibody, washed with phosphate-buffered saline (PBS) containing 0.05% Tween-20, and incubated with serial standards and plasma samples for 2 hours under horizontal agitation. After washing, biotinylated detection antibody was applied for 2 hours, followed by streptavidin-horseradish peroxidase for 20 minutes protected from light. Colorimetric development was initiated with tetramethylbenzidine (TMB) substrate, terminated with 2 N sulfuric acid, and read at 450 nm on a SpectraMax iD5 Multi-Mode Microplate Reader (Molecular Devices, San Jose, CA) using automated four-parameter standard curve interpolation.

### Electrochemiluminescence multiplex immunoassays

Maternal plasma concentrations of sFlt-1 and PlGF were quantified via electrochemiluminescence using a customized Human Angiogenesis Panel 1 multiplex assay (Meso Scale Discovery [MSD], Gaithersburg, MD). Plasma samples were diluted 10-fold, processed on multi-array plates per manufacturer specifications, and read on an MSD Sector Imager 2400. All measurements fell within dynamic standard curve bounds, with intra-assay and inter-assay coefficients of variation (CV) maintained <10% (<5% across the majority of runs).

### Sample size and analytical cohort accounting

Based on preliminary extracellular vesicle data,^19^ we postulated at least a 25% difference in circulating VASN or AGT between sPE cases and NTP controls. Achieving 80% statistical power at a two-sided α = 0.05 required at least 26 participants per gestational onset stratum. Overall, *N* = 79 participants (50 sPE cases and 29 NTP controls) underwent complete four-marker plasma quantification (VASN, AGT, sFlt-1, and PlGF) and were included in the primary biomarker comparisons, univariable ROC cutoff determinations, and cross-validated ML modeling (Appendix 1).

### Statistical analysis and machine learning pipeline

Demographic and clinical characteristics were summarized as mean ± standard deviation (SD) for continuous variables and counts (percentages) for categorical variables, with inter-group differences assessed via unpaired two-tailed Student’s *t*-tests (or Mann–Whitney *U* tests) and Fisher’s exact or chi-square tests, respectively. Raw biomarker ratios (AGT/VASN and sFlt-1/PlGF) were calculated prior to base-10 logarithmic (log_10_) transformation. Overall, two-group biomarker differences (NTP vs. sPE) were evaluated on log_10_-transformed values using unpaired two-tailed Student’s *t*-tests (confirmed via Welch’s *t*-test and Mann–Whitney *U* sensitivity checks). Subgroup comparisons across early-onset (<34 weeks) and late-onset (≥34 weeks) strata were evaluated using two-way analysis of variance (ANOVA) followed by Šídák’s post-hoc test for multiple comparisons. Within-group associations between maternal BMI and each biomarker or ratio were tested separately in NTP and sPE cohorts via ordinary least squares (OLS) linear regression, and multivariable confounder adjustment was performed via standardized multivariable logistic regression reporting adjusted odds ratios (aOR) per 1-SD increase.

Supervised ML modeling was implemented in Python (v3.10+) using scikit-learn, scipy, statsmodels, and matplotlib.^29–32^ To stabilize variance across multi-marker feature scales, regularized log-transformed (RLD) features were evaluated across three candidate feature sets: the 2-ratio set (AGT/VASN, sFlt-1/PlGF), the 4-individual-marker set (AGT, VASN, sFlt-1, PlGF), and the complete 6-feature set. Three algorithms, Logistic Regression (LR), Random Forest (RF), and linear-kernel Support Vector Machines (SVM), were evaluated both unrefined and following recursive feature elimination with cross-validation (RFECV) optimizing ROC AUC.^33,34^ Because of the moderate cohort size (*N* = 79), out-of-fold predicted probabilities were generated via stratified 5-fold cross-validation (fixed random seed) rather than a single holdout split, and model generalization was audited via learning curves and the training-minus-validation AUC overfitting gap. Optimal probability and concentration cutoffs were identified via Youden’s Index (*J* = sensitivity + specificity − 1),^35^ alongside dual rule-out (≥95% sensitivity) and rule-in (≥90% specificity) triage analyses. Predictive values (PPV and NPV) and locally weighted scatterplot-smoothed (LOESS) Decision Curve Analysis (DCA) net benefit were Bayes-calibrated to a standard 5% general obstetric preeclampsia prevalence, with sensitivity sweeps across 3%, 5%, 10%, and 15% pre-test prevalences.^36,37^ Pairwise AUC differences (DeLong/bootstrap *P*-values) and Net Reclassification Indices (NRI with 1,000-iteration bootstrap 95% confidence intervals) were benchmarked against univariable sFlt-1/PlGF. Prospective validation sample-size precision and Riley heuristic shrinkage were modeled using Hanley and McNeil standard error equations for a target cohort of *N* = 1,500.^40,41^ All analysis code is publicly archived at https://github.com/Kuksika63/Upgraded_ML_sPE_NTP.

## Results

### Study population and clinical characteristics

Baseline clinical and demographic characteristics for the *n* = 72 participants with complete chart abstractions (43 sPE [19 early-onset, 24 late-onset] and 29 NTP controls [13 early-onset, 16 late-onset]) are summarized in **Table 1**. There were no statistically significant differences in maternal age or gestational age at sampling between the overall sPE and NTP cohorts, nor within the early-onset (<34 weeks) or late-onset (≥34 weeks) strata (*P* >.31 for all comparisons). Racial and ethnic distributions were similarly balanced across groups (*P* >.24), with the majority identifying as Black/African American or White, alongside three Latina participants in each group and one Asian participant in the sPE cohort. As clinically expected, systolic and diastolic blood pressures were markedly elevated in sPE overall and across both onset phenotypes compared with GA-matched NTP controls (*P* <.0001). Maternal BMI was significantly higher in the overall sPE cohort than in NTP controls (38.91 ± 10.78 vs. 28.59 ± 4.87 kg/m^2^; *P* <.0001); on subgroup stratification, this difference was statistically significant in late-onset sPE (40.44 ± 12.31 vs. 28.82 ± 4.53 kg/m^2^; *P* =.0011) and borderline non-significant in early-onset sPE (36.87 ± 8.23 vs. 28.33 ± 5.40 kg/m^2^; *P* =.0514).

**Table 1.** Clinical and Demographic Characteristics of the Study Cohort.

| **Characteristic** | **Normotensive Controls (NTP)** | **Severe Preeclampsia (sPE)** | **P-value (esPE vs. eNTP)** | **P-value (lsPE vs. lNTP)** | **P-value (NTP vs. sPE)** |
|---|---|---|---|---|---|
| Cohort Stratification |  |  |  |  |  |
| Early-Onset Subgroup (24–33 6/7 wk) | eNTP (n = 13) | esPE (n = 19) | — | — | — |
| Late-Onset Subgroup (34–38 6/7 wk) | lNTP (n = 16) | lsPE (n = 24) | — | — | — |
| Combined Complete-Chart Cohort | NTP (n = 29) | sPE (n = 43) | — | — | — |
| **Maternal Age (years)** |  |  | 0.6497 | 0.9360 | 0.5980 |
| Early-Onset Subgroup | 26.15 ± 6.20 | 28.42 ± 3.75 |  |  |  |
| Late-Onset Subgroup | 26.56 ± 5.28 | 27.58 ± 6.08 |  |  |  |
| Combined | 26.38 ± 5.61 | 27.95 ± 5.14 |  |  |  |
| **Gestational Age at Sampling (weeks)** |  |  | 0.3146 | 0.9318 | 0.6675 |
| Early-Onset Subgroup | 29.59 ± 2.87 | 30.87 ± 2.56 |  |  |  |
| Late-Onset Subgroup | 36.82 ± 1.47 | 36.43 ± 1.24 |  |  |  |
| Combined | 33.58 ± 4.25 | 33.97 ± 3.38 |  |  |  |
| **Race (Black / African American vs. White), n (%)** |  |  | 0.2491 | >0.9999 | 0.6148 |
| Black / African American — Early Subgroup | 2 (15.38%) | 7 (36.84%) |  |  |  |
| Black / African American — Late Subgroup | 7 (46.67%) | 10 (43.48%) |  |  |  |
| Black / African American — Combined | 9 (34.62%) | 17 (43.18%) |  |  |  |
| White — Early Subgroup | 11 (84.62%) | 12 (63.16%) |  |  |  |
| White — Late Subgroup | 8 (53.33%) | 13 (56.52%) |  |  |  |
| White — Combined | 19 (65.38%) | 25 (56.82%) |  |  |  |
| **Body Mass Index (kg/m<sup>2</sup>)** |  |  | 0.0514 | 0.0011* | <0.0001* |
| Early-Onset Subgroup | 28.33 ± 5.40 | 36.87 ± 8.23 |  |  |  |
| Late-Onset Subgroup | 28.82 ± 4.53 | 40.44 ± 12.31 |  |  |  |
| Combined | 28.59 ± 4.87 | 38.91 ± 10.78 |  |  |  |
| **Systolic Blood Pressure (mmHg)** |  |  | <0.0001* | <0.0001* | <0.0001* |
| Early-Onset Subgroup | 118.90 ± 8.45 | 164.26 ± 22.00 |  |  |  |
| Late-Onset Subgroup | 125.07 ± 9.59 | 162.25 ± 18.27 |  |  |  |
| Combined | 122.60 ± 9.48 | 163.10 ± 19.82 |  |  |  |
| **Diastolic Blood Pressure (mmHg)** |  |  | <0.0001* | <0.0001* | <0.0001* |
| Early-Onset Subgroup | 72.30 ± 7.51 | 94.68 ± 12.16 |  |  |  |
| Late-Onset Subgroup | 75.27 ± 7.64 | 97.12 ± 15.01 |  |  |  |
| Combined | 74.08 ± 7.58 | 96.05 ± 13.72 |  |  |  |

Data are presented as Mean ± SD for continuous variables and n (%) for categorical variables among participants with complete clinical chart abstractions (n = 72; overall plasma immunoassay and ML cohort N = 79 [29 NTP, 50 sPE], with 3 Latina participants in each group and 1 Asian participant in the sPE group). eNTP: early normotensive pregnant; lNTP: late normotensive pregnant; esPE: early-onset severe preeclampsia; lsPE: late-onset severe preeclampsia. \*Statistically significant (P < 0.05).

### Circulating biomarker profiles across overall and gestational onset cohorts

Across the full immunoassay cohort (*N* = 79: 29 NTP, 50 sPE), circulating log_10_-transformed VASN concentrations were significantly decreased in women with sPE compared with NTP controls (3.674 ± 0.167 vs. 3.991 ± 0.269 log_10_ pg/mL; *P* <.0001), closely mirroring the angiogenic reduction observed for PlGF (1.694 ± 0.407 vs. 2.242 ± 0.422 log_10_ pg/mL; *P* <.0001; **Figure 1, A and B**). Conversely, maternal plasma AGT was significantly elevated in sPE (5.620 ± 0.257 vs. 5.215 ± 0.465 log_10_ pg/mL; *P* <.0001), tracking parallel to sFlt-1 elevation (4.501 ± 0.465 vs. 3.844 ± 0.436 log_10_ pg/mL; *P* <.0001; **Figure 1, C and D**). Consequently, the novel log_10_(AGT/VASN) ratio was markedly elevated in sPE relative to controls (1.963 ± 0.343 vs. 1.258 ± 0.563; *P* <.0001), achieving a magnitude of separation parallel to log_10_(sFlt-1/PlGF) (2.814 ± 0.634 vs. 1.623 ± 0.731; *P* <.0001; **Figure 1, E and F**).

**Figure 1.**
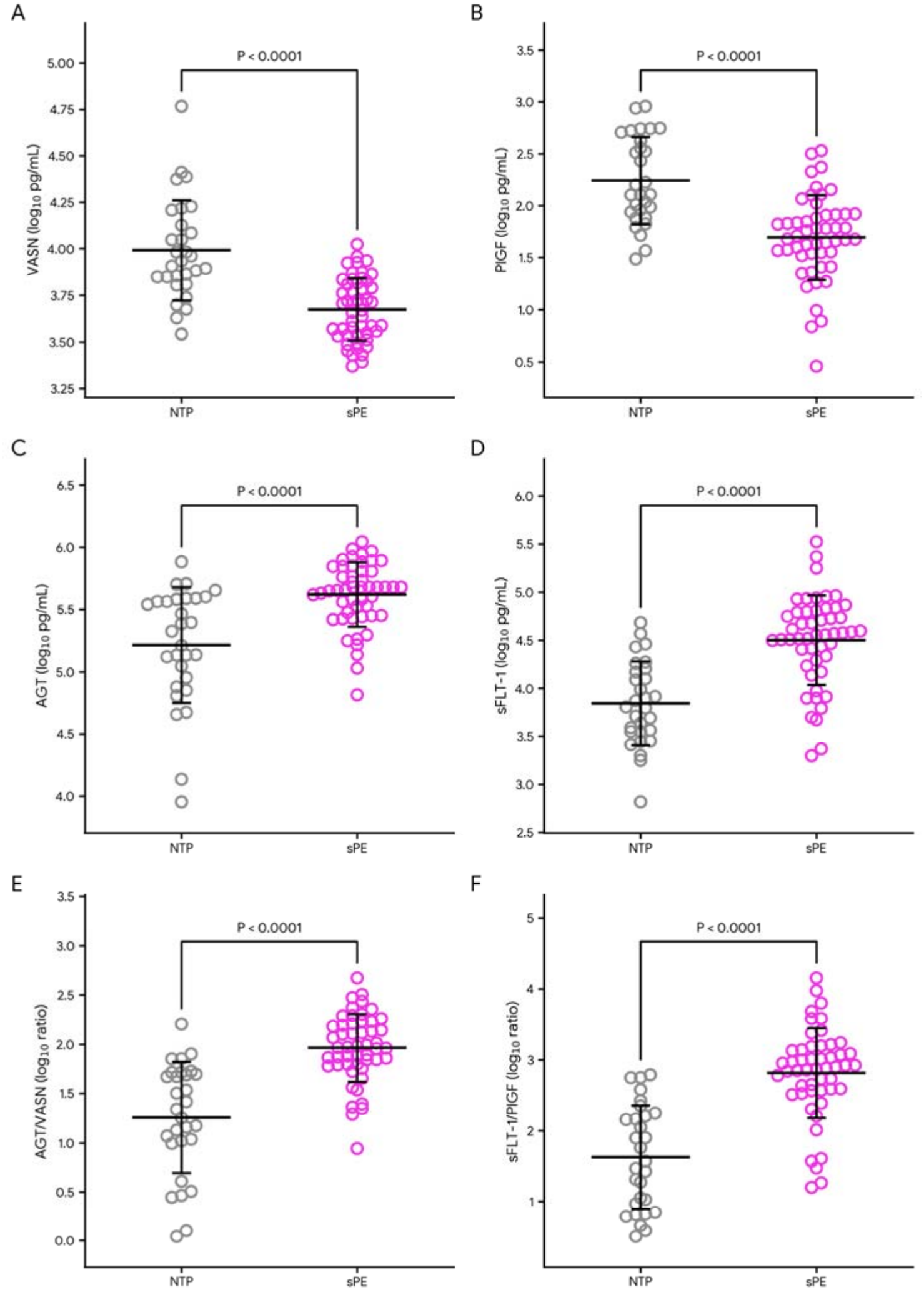
Maternal plasma concentrations of novel and established vascular biomarkers and their ratios in normotensive pregnancy versus severe preeclampsia. Beeswarm dot plots comparing log_10_-transformed maternal plasma concentrations of (A) vasorin (VASN, log_10_ pg/mL), (B) placental growth factor (PlGF, log_10_ pg/mL), (C) angiotensinogen (AGT, log_10_ pg/mL), and (D) soluble fms-like tyrosine kinase-1 (sFlt-1, log_10_ pg/mL), alongside the log_10_-transformed diagnostic ratios (E) AGT/VASN and (F) sFlt-1/PlGF between normotensive pregnant controls (NTP, grey open circles; *n* = 29) and patients with severe preeclampsia (sPE, magenta open circles; *n* = 50). Horizontal central bars and error whiskers indicate group mean ± standard deviation (SD). Statistical significance between groups was determined using unpaired two-tailed Student’s *t*-tests (*P* < 0.0001 across all panels).

Stratification into early-onset (<34 weeks; 13 NTP, 19 sPE) and late-onset (≥34 weeks; 16 NTP, 25 sPE) subgroups demonstrated robust diagnostic consistency across gestational windows (**Figure 2**). Despite the reduced sample size within each gestational stratum, two-way ANOVA with Šídák’s post-hoc test confirmed that all four individual biomarkers remained significantly altered in both early-onset sPE (VASN *P* =.0002; PlGF *P* =.0003; AGT *P* =.0022; sFlt-1 *P* =.0005) and late-onset sPE (VASN *P* <.0001; PlGF *P* =.0001; AGT *P* =.0013; sFlt-1 *P* <.0001; **Figure 2, A–D**). Most notably, both composite ratios—AGT/VASN and sFlt-1/PlGF— maintained highly significant separation (*P* <.0001) across both early-onset and late-onset phenotypes (**Figure 2, E and F**).

**Figure 2.**
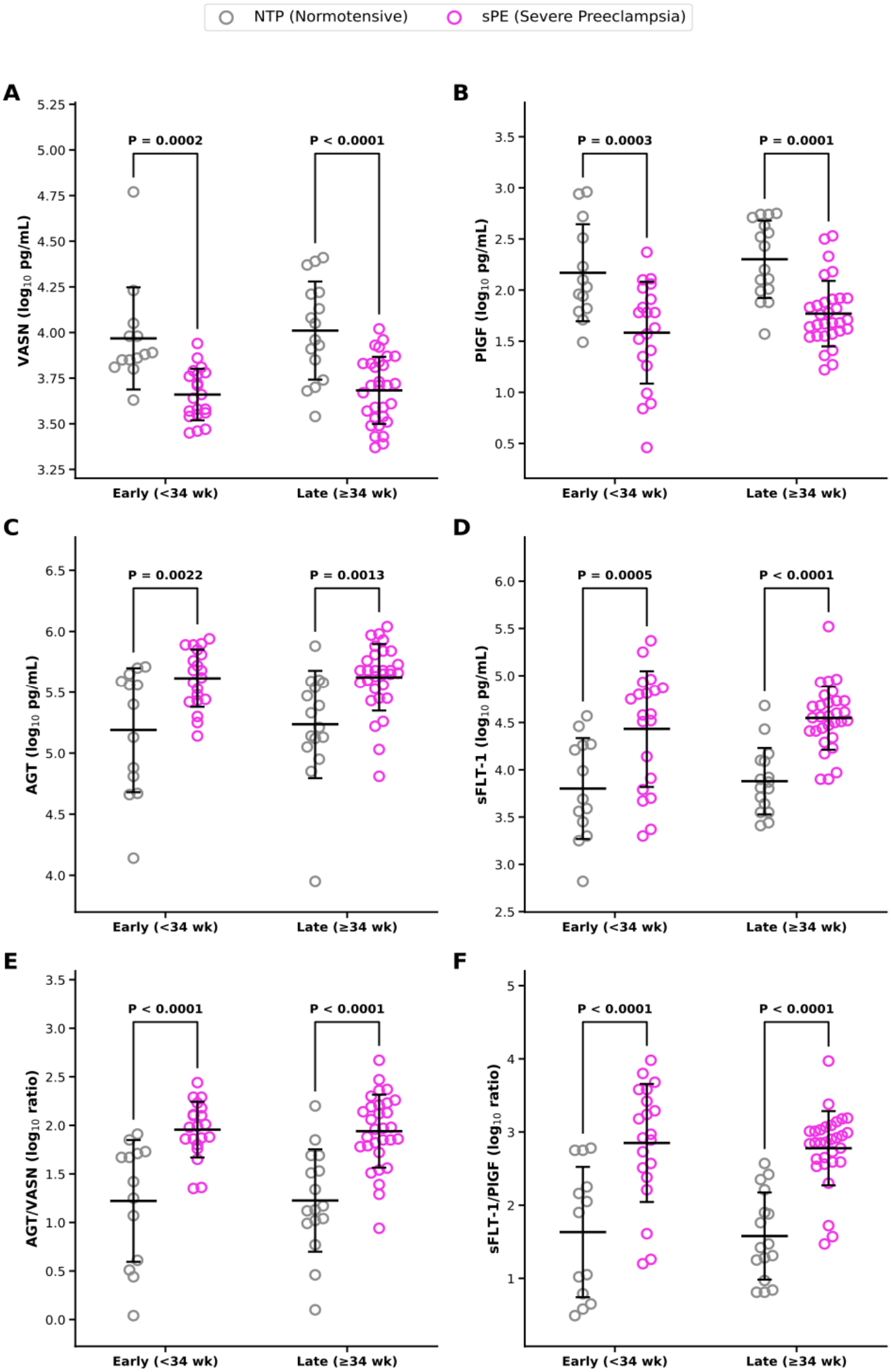
**Subgroup comparison of maternal plasma biomarkers and ratios stratified by early-onset versus late-onset gestational presentation**. Beeswarm dot plots displaying log_10_-transformed plasma concentrations of (A) VASN, (B) PlGF, (C) AGT, and (D) sFlt-1, as well as the log_10_-transformed diagnostic ratios (E) AGT/VASN and (F) sFlt-1/PlGF, stratified into early-onset (<34 weeks gestation; NTP *n* = 13, sPE *n* = 19) and late-onset (≥34 weeks gestation; NTP *n* = 16, sPE *n* = 25) cohorts. Individual participant values are plotted as open circles (NTP, grey; sPE, magenta), with overlaid horizontal bars and whiskers denoting group mean ± SD. Pairwise *P*-values within each gestational window were calculated via two-way analysis of variance (ANOVA) followed by Šídák’s post-hoc test for multiple comparisons.

### Diagnostic accuracy of individual biomarkers and single-pathway ratios

Univariable ROC analysis on log_10_-transformed markers demonstrated individual AUCs ranging from 0.790 (AGT) and 0.830 (PlGF) to 0.852 (both VASN and sFlt-1; **Figure 3A** and **Table 3**). Evaluating the markers as pathway ratios substantially improved discrimination: the novel AGT/VASN ratio achieved an AUC of 0.880, statistically indistinguishable from the FDA-approved sFlt-1/PlGF benchmark (AUC = 0.899 [0.900 rounded]; DeLong *P* =.331; NRI = −0.103 [95% CI: −0.259 to 0.036] in **Figure 3A**). At optimal Youden’s Index cutoffs (**Table 2**), AGT/VASN (log_10_ cutoff ≥1.76) yielded 80.0% sensitivity and 86.2% specificity, corresponding to a PPV of 23.4% and NPV of 98.8% at a 5% pre-test prevalence (PPV 39.2% at 10% and 50.6% at 15% prevalence), matching the operating profile of sFlt-1/PlGF (log_10_ cutoff ≥2.51; 82.0% sensitivity, 86.2% specificity, PPV 23.8%, NPV 98.9% at 5% prevalence).

**Figure 3.**
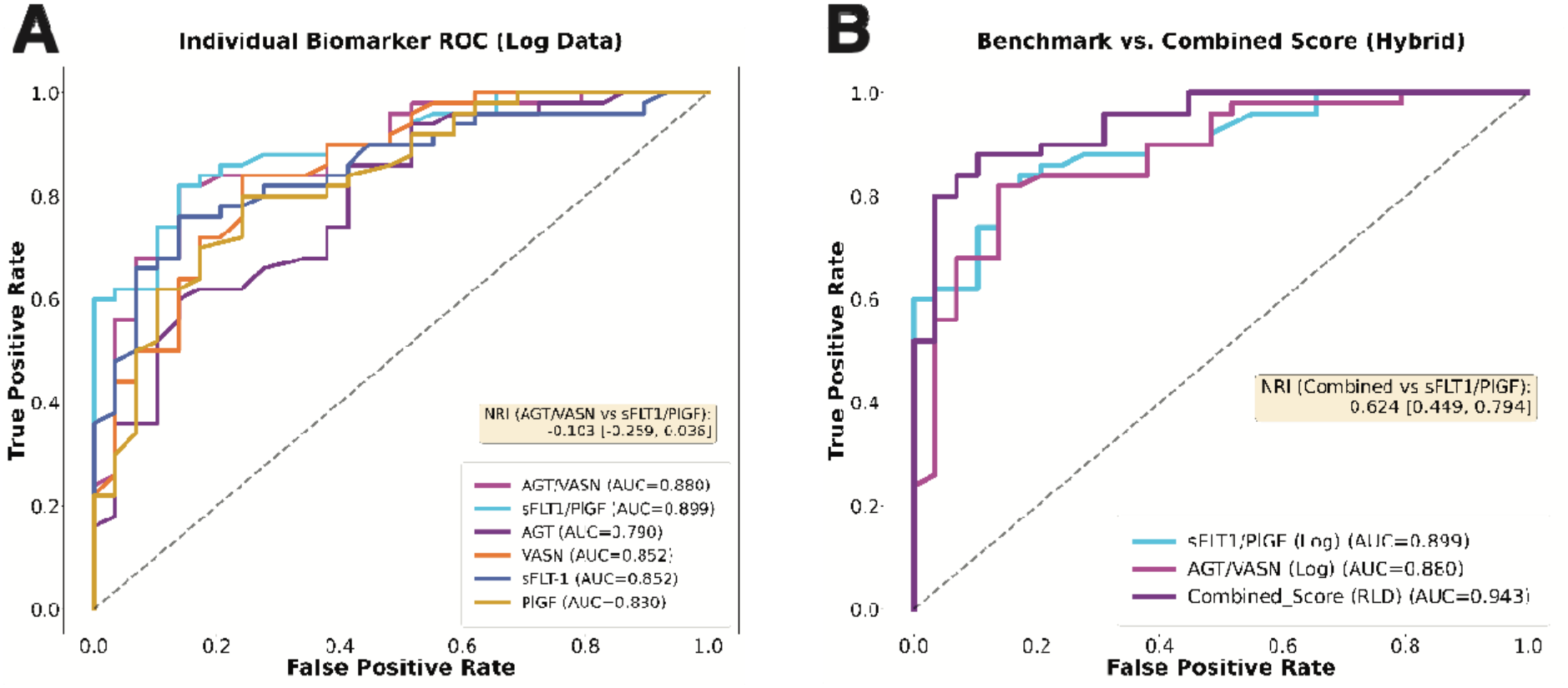
Receiver operating characteristic (ROC) curves comparing individual biomarkers, single-pathway ratios, and the bivariable dual-ratio composite model. **(A)** Univariable ROC curves derived from log_10_-transformed plasma biomarkers (AGT, VASN, sFlt-1, PlGF) and biological ratios (AGT/VASN and sFlt-1/PlGF). The inset box reports the Net Reclassification Index (NRI) with 95% bootstrap confidence intervals comparing AGT/VASN (AUC = 0.880) against the clinical benchmark sFlt-1/PlGF (AUC = 0.899). **(B)** ROC comparison of univariable log_10_-transformed sFlt-1/PlGF and AGT/VASN ratios against the cross-validated bivariable dual-ratio logistic regression model (Combined_Score, evaluated on regularized log-transformed [RLD] ratios via stratified 5-fold out-of-fold prediction; AUC = 0.943). The inset box displays the NRI and 95% bootstrap confidence interval comparing the dual-ratio composite score against the sFlt-1/PlGF level. Dashed diagonal lines represent random classification (AUC = 0.50).

**Table 2.** Univariable Diagnostic Cutoffs (Youden’s Index) and Prevalence-Adjusted Predictive Values (N = 79)

| **Biomarker / Ratio** | **Direction in sPE** | **Optimal Cutoff (log₁₀ scale)** | **Youden Index** | **Sens** | **Spec** | **PPV (5%)** | **NPV (5%)** | **PPV (10%)** | **NPV (10%)** | **PPV (15%)** | **NPV (15%)** |
|---|---|---|---|---|---|---|---|---|---|---|---|
| **AGT/VASN** | Increased in sPE | ≥ 1.76 | 0.6621 | 0.80 | 0.8621 | 0.2339 | 0.9879 | 0.3919 | 0.9749 | 0.5058 | 0.9607 |
| **sFlt-1/PlGF** | Increased in sPE | ≥ 2.51 | 0.6821 | 0.82 | 0.8621 | 0.2383 | 0.9891 | 0.3978 | 0.9773 | 0.5120 | 0.9645 |
| **AGT** | Increased in sPE | ≥ 5.62 | 0.4621 | 0.60 | 0.8621 | 0.1863 | 0.9762 | 0.3258 | 0.9510 | 0.4343 | 0.9243 |
| **VASN** | Decreased in sPE | ≤ 3.84 | 0.5986 | 0.84 | 0.7586 | 0.1548 | 0.9890 | 0.2788 | 0.9771 | 0.3805 | 0.9641 |
| **sFlt-1** | Increased in sPE | ≥ 4.29 | 0.6221 | 0.76 | 0.8621 | 0.2248 | 0.9856 | 0.3797 | 0.9700 | 0.4930 | 0.9532 |
| **PlGF** | Decreased in sPE | ≤ 1.92 | 0.5586 | 0.80 | 0.7586 | 0.1485 | 0.9863 | 0.2691 | 0.9715 | 0.3690 | 0.9555 |

Optimal diagnostic thresholds were determined on log₁₀-transformed concentrations (pg/mL) and log₁₀-transformed ratios via Youden’s Index (J = Sensitivity + Specificity − 1) across N = 79 participants (29 NTP controls, 50 sPE cases). Positive Predictive Value (PPV) and Negative Predictive Value (NPV) are Bayes-calibrated across 5%, 10%, and 15% pre-test preeclampsia prevalences.

**Table 3.** Comparative Performance of Individual Biomarkers, Dual-Ratio Models, and Machine Learning Classifiers (N = 79)

| **Model** | **Selected Features** | **Data** | **AUC** | **Sens** | **Spec** | **PPV (5%)** | **NPV (5%)** | **Gap** | **NRI** | **DeLong P** |
|---|---|---|---|---|---|---|---|---|---|---|
| **AGT/VASN** | N/A (Univariable) | Log | 0.880 | 0.800 | 0.862 | 0.234 | 0.988 | 0.002 | 0.103 | 0.331 |
| **sFlt-1/PlGF (Benchmark)** | N/A (Benchmark) | Log | 0.900 | 0.820 | 0.862 | 0.238 | 0.989 | 0.003 | 0.000 (Ref) | 1.000 |
| **AGT** | N/A (Univariable) | Log | 0.790 | 0.600 | 0.862 | 0.186 | 0.976 | 0.002 | -0.034 | 0.052 |
| **VASN** | N/A (Univariable) | Log | 0.852 | 0.840 | 0.759 | 0.155 | 0.989 | 0.003 | -0.034 | 0.210 |
| **sFlt-1** | N/A (Univariable) | Log | 0.852 | 0.760 | 0.862 | 0.225 | 0.986 | 0.003 | -0.034 | 0.028 |
| **PlGF** | N/A (Univariable) | Log | 0.830 | 0.800 | 0.759 | 0.149 | 0.986 | 0.024 | -0.034 | 0.005 |
| **LR 2-Feature (Log)** | AGT/VASN, sFlt-1/PlGF | Log | 0.948 | 0.960 | 0.828 | 0.227 | 0.997 | 0.006 | 0.733 | 0.022 |
| **LR 2-Feature (RLD)** | AGT/VASN, sFlt-1/PlGF | RLD | 0.944 | 0.960 | 0.828 | 0.227 | 0.997 | 0.006 | 0.733 | 0.054 |
| **Logistic Regression (Unref 2-Feat)** | All 2 (AGT/VASN, sFlt-1/PlGF) | RLD | 0.944 | 0.960 | 0.828 | 0.227 | 0.997 | 0.006 | 0.733 | 0.049 |
| **Random Forest (Unref 2-Feat)** | All 2 (AGT/VASN, sFlt-1/PlGF) | RLD | 0.924 | 0.960 | 0.828 | 0.227 | 0.997 | 0.073 | 0.733 | 0.292 |
| **SVM (Unref 2-Feat)** | All 2 (AGT/VASN, sFlt-1/PlGF) | RLD | 0.934 | 0.980 | 0.793 | 0.200 | 0.999 | 0.006 | 0.733 | 0.142 |
| **Logistic Regression (Unref 4-Feat)** | All 4 (AGT, VASN, sFlt-1, PlGF) | RLD | 0.944 | 0.900 | 0.897 | 0.314 | 0.994 | 0.012 | 0.733 | 0.050 |
| **Random Forest (Unref 4-Feat)** | All 4 (AGT, VASN, sFlt-1, PlGF) | RLD | 0.912 | 0.900 | 0.828 | 0.216 | 0.994 | 0.065 | 0.664 | 0.356 |
| **SVM (Unref 4-Feat)** | All 4 (AGT, VASN, sFlt-1, PlGF) | RLD | 0.942 | 0.920 | 0.862 | 0.260 | 0.995 | 0.017 | 0.699 | 0.044 |
| **Logistic Regression (Refined 4-Feat)** | AGT, VASN, sFlt-1, PlGF | RLD | 0.944 | 0.900 | 0.897 | 0.314 | 0.994 | 0.012 | 0.733 | 0.041 |
| **Random Forest (Refined 4-Feat)** | VASN, sFlt-1, PlGF | RLD | 0.911 | 0.980 | 0.759 | 0.176 | 0.999 | 0.057 | 0.699 | 0.357 |
| **SVM (Refined 4-Feat)** | AGT, VASN, sFlt-1, PlGF | RLD | 0.942 | 0.920 | 0.862 | 0.260 | 0.995 | 0.017 | 0.699 | 0.069 |
| **Logistic Regression (Unref 6-Feat)** | All 6 Features | RLD | 0.941 | 0.900 | 0.897 | 0.314 | 0.994 | 0.013 | 0.713 | 0.092 |
| **Random Forest (Unref 6-Feat)** | All 6 Features | RLD | 0.928 | 0.920 | 0.828 | 0.219 | 0.995 | 0.050 | 0.644 | 0.197 |
| **SVM (Unref 6-Feat)** | All 6 Features | RLD | 0.929 | 0.860 | 0.897 | 0.304 | 0.992 | 0.016 | 0.699 | 0.190 |
| **Logistic Regression (Refined 6-Feat)** | **AGT/VASN, sFlt-1/PlGF, VASN** | **RLD** | **0.947** | **0.920** | **0.897** | **0.319** | **0.995** | **0.005** | **0.768** | **0.060** |
| **Random Forest (Refined 6-Feat)** | AGT/VASN, sFlt-1/PlGF, AGT, VASN, sFlt-1, PlGF | RLD | 0.928 | 0.920 | 0.828 | 0.219 | 0.995 | 0.050 | 0.644 | 0.184 |
| **SVM (Refined 6-Feat)** | **AGT/VASN, sFlt-1/PlGF, VASN, sFlt-1** | **RLD** | **0.948** | **0.920** | **0.897** | **0.319** | **0.995** | **0.008** | **0.679** | **0.043** |

Out-of-fold predictions were evaluated via stratified 5-fold cross-validation across N = 79 participants (29 NTP, 50 sPE). PPV and NPV are adjusted to a 5% baseline preeclampsia prevalence. Gap denotes mean training minus validation ROC AUC. NRI (Net Reclassification Index) and bootstrap DeLong P-values are benchmarked against univariable sFlt-1/PlGF. Top-performing RFECV-refined Logistic Regression (soft orange highlight) and SVM (soft gold highlight) models achieve optimal PPV (0.319) and minimal overfitting.

### Dual-ratio integration and supervised machine learning optimization

Combining both pathway ratios (AGT/VASN and sFlt-1/PlGF) into a cross-validated bivariable logistic regression model substantially exceeded single-ratio discrimination, raising out-of-fold AUC to 0.943–0.944 on RLD features (**Figure 3B**, combined_Score; NRI = 0.624 [95% CI: 0.449–0.794]) and 0.948 on log_10_-transformed ratios (96.0% sensitivity, 82.8% specificity, NPV 0.997, DeLong *P* =.022; **Table 3**).

To determine whether supervised ML across individual markers and ratios could further improve specificity and PPV without overfitting, we systematically evaluated LR, RF, and SVM across 2-, 4-, and 6-feature RLD matrices with and without RFECV feature selection (**Table 3**). When trained on the four individual markers (AGT, VASN, sFlt-1, PlGF), LR achieved an AUC of 0.944 with improved specificity (89.7%) and 5%-prevalence PPV (0.314; DeLong *P* =.041), with RFECV retaining all four markers. Expanding the candidate pool to all six features (the four individual markers plus both ratios) coupled with RFECV yielded the highest overall diagnostic performance in both the **refined LR model** (retaining AGT/VASN, sFlt-1/PlGF, and VASN; AUC = 0.947, sensitivity = 92.0%, specificity = 89.7%, PPV = 0.319, NPV = 0.995, NRI = 0.768, DeLong *P* =.060) and the **refined SVM model** (retaining AGT/VASN, sFlt-1/PlGF, VASN, and sFlt-1; AUC = 0.948, sensitivity = 92.0%, specificity = 89.7%, PPV = 0.319, NPV = 0.995, NRI = 0.679, DeLong *P* =.043). Relative to the sFlt-1/PlGF benchmark, these refined models improved AUC by +0.047 to +0.048, sensitivity by +10.0 percentage points (82.0% to 92.0%), specificity by +3.5 percentage points (86.2% to 89.7%), and 5%-prevalence PPV by +8.1 percentage points (23.8% to 31.9%, representing a 34% relative gain in PPV). Furthermore, multi-parametric validation confirmed superior net clinical benefit across actionable risk thresholds on DCA (**Figure 4, A and B**) and tight convergence between training and validation learning curves with negligible overfitting gaps (0.005 for refined LR and 0.008 for refined SVM; **Figure 4C** and **Table 3**).

**Figure 4.**
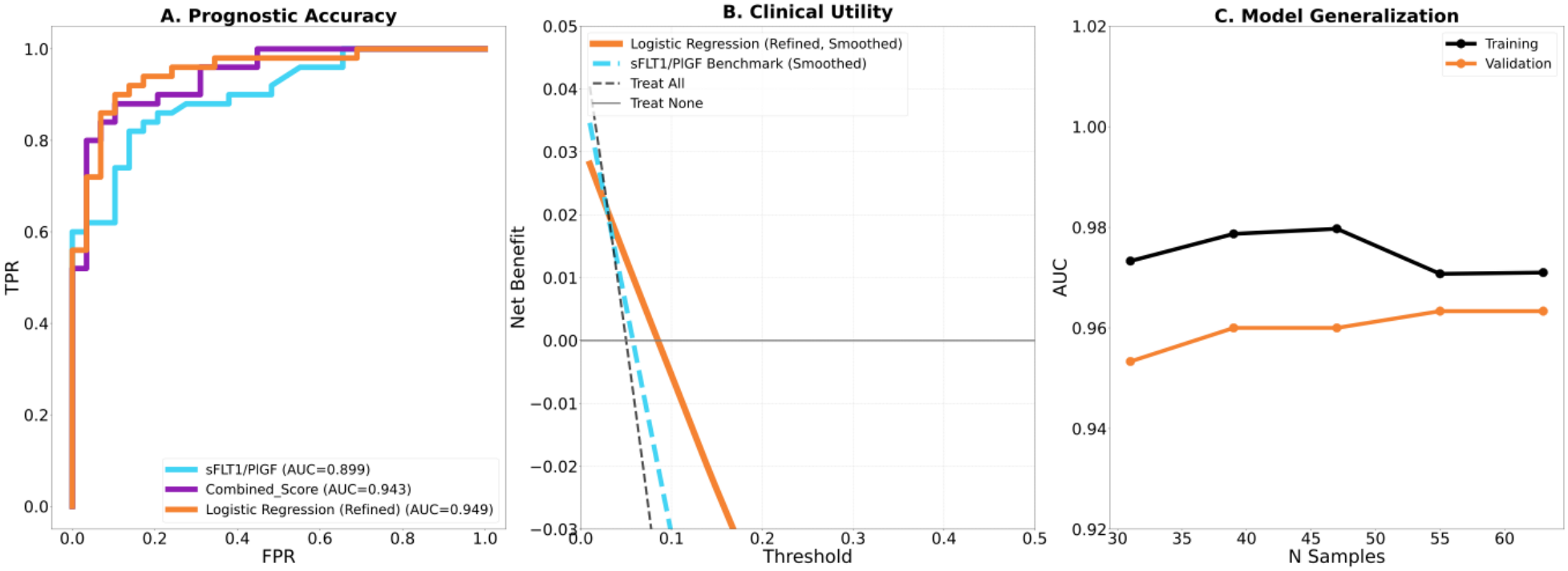
**Multi-parametric validation of the refined machine learning diagnostic model**. **(A) Prognostic Accuracy:** ROC curves comparing out-of-fold diagnostic discrimination across the univariable sFlt-1/PlGF benchmark (AUC = 0.899), the bivariable dual-ratio composite score (Combined_Score, AUC = 0.943), and the recursive feature elimination with cross-validation (RFECV)-refined multivariable Logistic Regression model (AUC = 0.949). **(B) Clinical Utility:** Decision curve analysis (DCA) displaying locally weighted scatterplot-smoothed (LOESS) net clinical benefit across actionable risk threshold probabilities (0.01–0.50) modeled at a 5% baseline disease prevalence. The refined Logistic Regression model (solid orange) is compared against the sFlt-1/PlGF level (dashed cyan), a default ‘Treat All’ strategy (dashed black), and a ‘Treat None’ strategy (solid horizontal grey line at net benefit = 0). **(C) Model Generalization:** Stratified 5-fold cross-validation learning curves plotting mean training AUC (black circles) and out-of-fold validation AUC (orange circles) across increasing training sample sizes, demonstrating convergence and minimal overfitting gap.

### Independence from maternal bmi and clinical confounders

Because maternal BMI was elevated in the sPE referral cohort, we rigorously tested whether adiposity influenced circulating biomarker concentrations or confounded diagnostic classification. Separate within-group OLS linear regressions confirmed zero statistically significant correlation between maternal BMI and raw concentrations of VASN, PlGF, AGT, sFlt-1, AGT/VASN, or sFlt-1/PlGF within either NTP controls (*P* =.3351–.8545; **Supplementary Figure S1, A–F**) or sPE patients (*P* =.0870–.6912; **Supplementary Figure S2, A–F**). Moreover, in multivariable logistic regression simultaneously adjusting for maternal BMI, platelet count, gestational age at sampling, and maternal age (*n* = 68 complete cases; **Supplementary Figure S3**), both log_10_(AGT/VASN) (aOR = 8.05 per 1-SD increase; *P* =.002) and log_10_(sFlt-1/PlGF) (aOR = 7.06 per 1-SD increase; *P* =.003) remained powerful, statistically independent predictors of sPE, whereas the univariable association with maternal BMI became statistically non-significant (aOR = 2.79; *P* =.151). Accordingly, BMI was intentionally excluded from the primary ML classification models to ensure biochemical portability across obstetric populations with diverse obesity distributions.

### Prevalence sensitivity modeling and prospective cohort sample size projection

To evaluate clinical utility across obstetric care settings with differing baseline risk, we modeled LOESS-smoothed DCA net benefit (**Figure 5**) and continuous Bayes-calibrated PPV/NPV curves (**Supplementary Figure S4**) across pre-test prevalences from 1% to 30%. While high NPV (>98% at ≤15% prevalence) was preserved across settings, the net benefit and PPV advantage of the optimized multi-marker ML model over the sFlt-1/PlGF benchmark expanded progressively in higher-prevalence clinical triage scenarios (3%, 5%, 10%, and 15%; **Figure 5** and **Supplementary Figure S4**). Finally, prospective Hanley and McNeil precision modeling (**Supplementary Figure S5**) demonstrated that enrolling *N* = 1,500 pregnant women in an enriched high-risk obstetric cohort (≥10% expected preeclampsia incidence, or ≥5% incidence when prospective AUC ≥0.88) achieves a 95% confidence interval margin of error within ±0.05.

**Figure 5.**
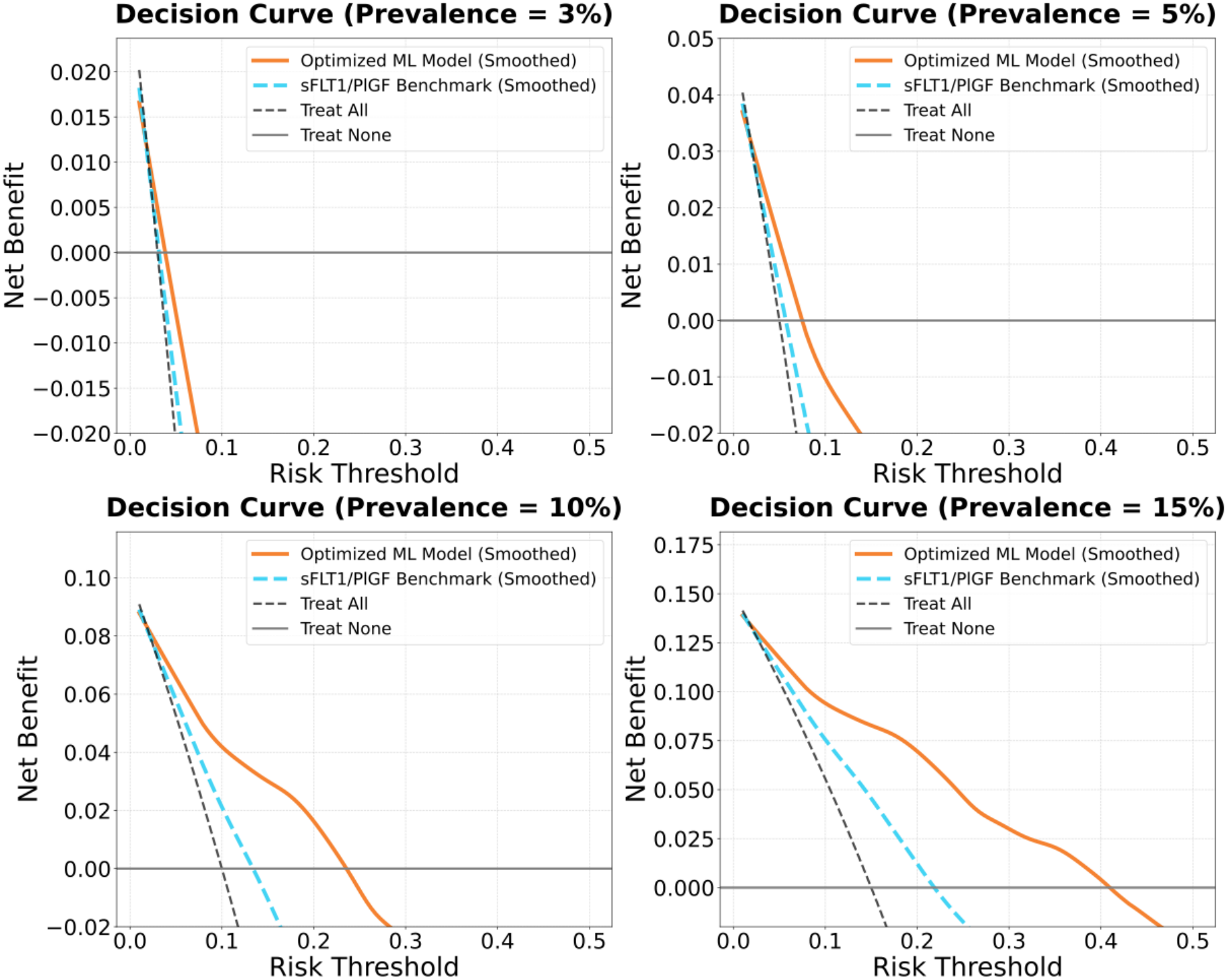
Decision curve analysis of net clinical benefit across simulated clinical disease prevalences. Four-panel decision curve analysis comparing LOESS-smoothed net clinical benefit between the optimized machine learning model (solid orange) and the sFlt-1/PlGF benchmark (dashed cyan) across risk threshold probabilities (0.01–0.50) under four clinical pre-test prevalence scenarios: routine low-risk obstetric screening (**3%** and **5%** prevalence; top row), enriched high-risk obstetric clinic (**10%** prevalence; bottom left), and tertiary maternal-fetal medicine referral triage (**15%** prevalence; bottom right). Dashed black lines denote the ‘Treat All’ strategy, and solid grey horizontal lines represent ‘Treat None’.

### Comment Principal findings

This study demonstrates that the novel maternal plasma biomarkers VASN and AGT, particularly when integrated as the AGT/VASN ratio, achieve diagnostic accuracy for severe preeclampsia (AUC = 0.880) comparable to the FDA-approved sFlt-1/PlGF benchmark (AUC = 0.899). Across both early-onset (<34 weeks) and late-onset (≥34 weeks) clinical presentations, VASN was consistently downregulated and AGT upregulated in sPE, with the composite AGT/VASN ratio maintaining robust statistical separation (*P* <.0001) completely independent of maternal BMI, age, gestational age, and platelet count. Crucially, combining the novel vascular/RAAS markers with established placental angiogenic markers via RFECV-refined ML algorithms (LR and SVM) elevated cross-validated AUC to 0.947–0.948 and increased 5%-prevalence PPV from 23.8% to 31.9% while preserving a 99.5% NPV.

### Results in the context of what is known

The diagnostic synergy between AGT/VASN and sFlt-1/PlGF reflects the multi-systemic pathophysiology of preeclampsia.^5,8,19^ Whereas sFlt-1 and PlGF primarily index syncytiotrophoblast anti-angiogenic stress,^9,10,42^ AGT and VASN capture systemic vasoactive tone and maternal vascular wall resilience.^15–17,21,47^ Angiotensin II, generated via cleavage of hepatic and decidual AGT, acts as a potent vasoconstrictor and pro-inflammatory mediator in preeclamptic vessels,^17,21–23,47^ whereas VASN functions much like PlGF to preserve endothelial homeostasis by attenuating maladaptive TGF-β signaling and vascular smooth muscle injury.^15,16,19,46^ As we previously reported, circulating extracellular vesicle VASN is markedly depleted in sPE plasma and directly mediates endothelial dysfunction, while AGT is concomitantly enriched.^19,20^ Pairing elevated AGT with depleted VASN as an AGT/VASN ratio amplifies the signal-to-noise ratio of systemic maternal vascular decompensation.^19,20^ In clinical practice, while sFlt-1/PlGF excels at short-term rule-out,^9,12,42^ angiogenic ratios alone exhibit wider biological overlap in late-onset and term preeclampsia where maternal cardiovascular susceptibility predominates over severe early placental malperfusion.^8,43^ Incorporating AGT/VASN alongside sFlt-1/PlGF captures both placental angiogenic imbalance and maternal RAAS/endothelial stress, explaining the substantial improvement in specificity and PPV.

### Clinical and research implications

A central clinical limitation of single-ratio angiogenic testing at general obstetric prevalences (3%–5%) is modest PPV, which can lead to unnecessary hospitalization or iatrogenic intervention if used as a standalone rule-in test.^9–10,12^ Our findings demonstrate that parsimonious 3- to 4-feature linear ML classifiers (refined LR and linear SVM) outperform complex tree ensembles (RF, which showed larger training-validation gaps of 0.050–0.073) and meaningfully boost rule-in PPV and net clinical benefit across risk thresholds.^36,44^ In enriched high-risk obstetric clinics (10%–15% pre-test prevalence), this multi-pathway signature widens the net clinical benefit margin substantially (**Figure 5**), offering a quantitative framework for precision obstetric triage rather than rigid single-analyte cutoffs.^13,44^

### Strengths and limitations

Key strengths of this investigation include the direct head-to-head benchmarking of novel vascular/RAAS markers against FDA-approved angiogenic markers on identical plasma aliquots, balanced gestational-age matching across early- and late-onset strata, rigorous within-fold cross-validation with learning-curve generalization audits, and comprehensive statistical exclusion of BMI confounding. Several limitations warrant consideration. First, maternal blood was collected upon Labor and Delivery admission in patients with established sPE; thus, while our results establish proof-of-concept diagnostic discrimination and pathway complementarity, they do not directly measure pre-symptomatic predictive performance weeks prior to clinical onset.^11,42^ Second, maternal BMI was significantly higher in our sPE cohort than in normotensive controls, particularly in late-onset disease. Although maternal obesity is a known epidemiological risk factor associated with systemic inflammation and altered maternal hemodynamics,^2, 45^ three independent lines of evidence rule out BMI confounding in our biomarker findings: (1) OLS linear regressions showed flat, non-significant slopes between BMI and all six biomarkers/ratios within both NTP and sPE cohorts (**Supplementary Figures S1–S2**); (2) multivariable adjustment confirmed strong independent odds ratios for both log₁₀ (AGT/VASN) (aOR = 8.05, *P* =.002) and log₁₀ (sFlt-1/PlGF) (aOR = 7.06, *P* =.003; **Supplementary Figure S3**); and (3) in the early-onset stratum where BMI did not differ significantly between cases and controls (*P* =.0514), all six individual biomarkers and ratios maintained highly significant diagnostic separation (**Figure 2**). Moreover, excluding BMI from our primary ML classifiers prevented case-control obesity skew from artificially inflating specificity. Finally, our sample size (*N* = 79) necessitated 5-fold cross-validation rather than an external multi-center holdout cohort.^40,44^ Thus, further prospective, multicenter longitudinal studies are warranted to investigate serial AGT/VASN and sFlt-1/PlGF levels beginning from the first and second trimesters to assess pre-symptomatic predictive performance, determine action thresholds, and confirm the two-pathway model among larger and ethnically diverse populations with obesity subtypes.

## Conclusions

This study has demonstrated that the maternal plasma AGT/VASN ratio is a robust, BMI-independent vascular biomarker for severe preeclampsia that achieves diagnostic accuracy equivalent to the sFlt-1/PlGF ratio across both early-onset and late-onset disease. Furthermore, integrating circulating AGT and VASN with sFlt-1 and PlGF within parsimonious machine learning models enhances positive predictive value and clinical net benefit across risk thresholds. These findings underscore the utility of combining vascular/RAAS and angiogenic pathways for risk stratification in severe preeclampsia and support prospective multi-timepoint validation studies across mid-to-late gestation to establish pre-onset clinical utility in routine and high-risk obstetric care.

## Data Availability

All data produced in the present study are available upon reasonable request to the authors

