## Supplementary Figure S1 for "Complementary Vascular and Angiogenic Biomarker Pathways in Early- and Late-Onset Severe Preeclampsia: A Prospective Case-Control Comparison of Angiotensinogen/Vasorin and sFlt-1/PlGF"

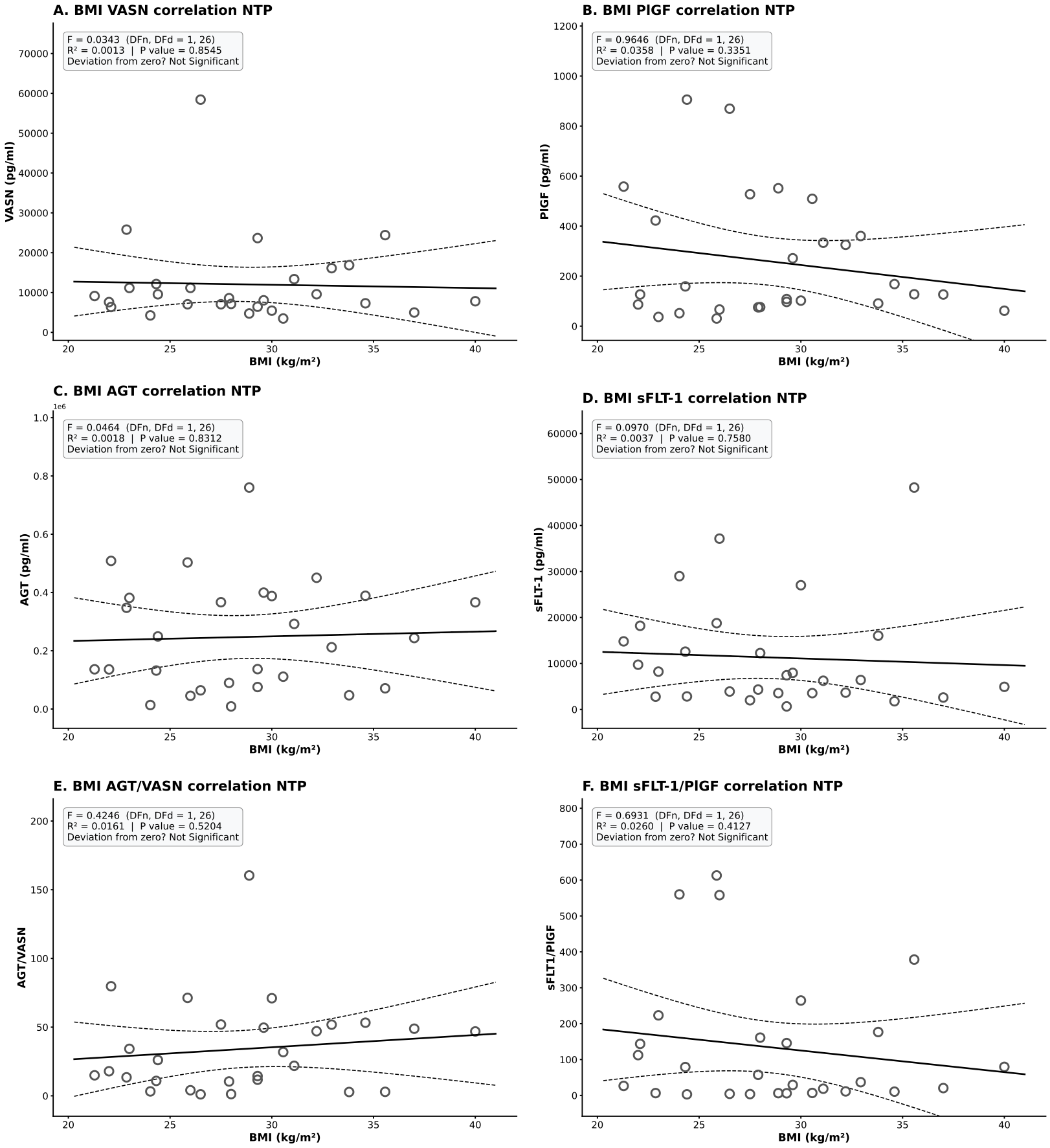

**Supplementary Figure S1. Within-group linear regression analysis of maternal body mass index (BMI) versus plasma biomarker levels and ratios in normotensive controls.** Ordinary least squares (OLS) linear regression scatter plots evaluating the relationship between maternal BMI (kg/m^2^) and raw circulating concentrations of **(A)** VASN (pg/mL), **(B)** PlGF (pg/mL), **(C)** AGT (pg/mL), and **(D)** sFlt-1 (pg/mL), alongside the **(E)** AGT/VASN and **(F)** sFlt-1/PlGF ratios within the normotensive pregnant (NTP) cohort (*n* = 28 complete BMI pairs; DFn, DFd = 1, 26). Open circles represent individual participants, solid black lines denote the best-fit linear regression slope, and dashed black curves indicate 95% confidence bands. Inset boxes report the *F*-statistic, coefficient of determination (*R*^2^), and two-tailed *P*-value testing for non-zero slope (*P* > 0.33 across all panels).
