## Supplementary Figure S2 for "Complementary Vascular and Angiogenic Biomarker Pathways in Early- and Late-Onset Severe Preeclampsia: A Prospective Case-Control Comparison of Angiotensinogen/Vasorin and sFlt-1/PlGF"

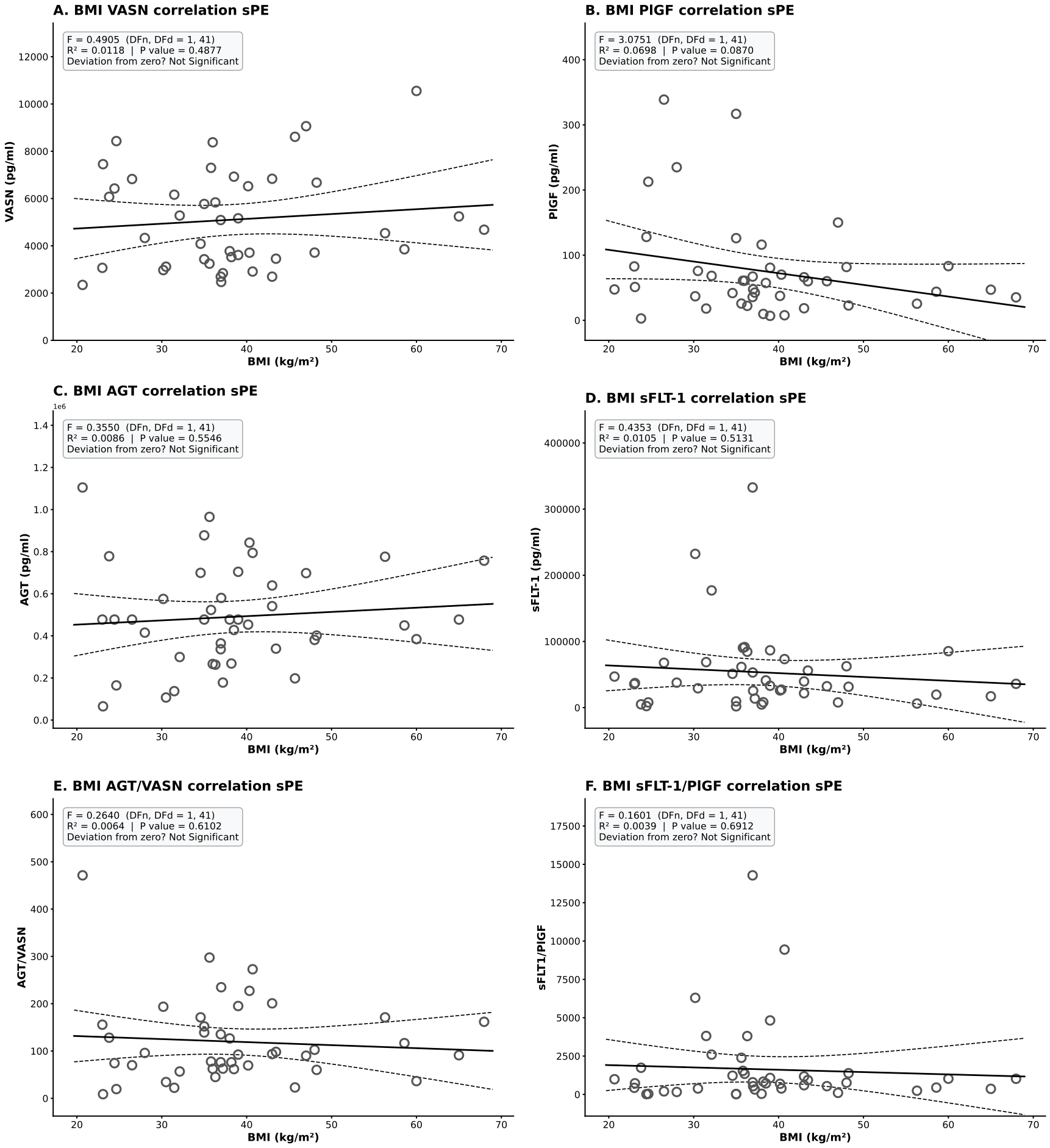

**Supplementary Figure S2. Within-group linear regression analysis of maternal body mass index (BMI) versus plasma biomarker levels and ratios in severe preeclampsia.** Ordinary least squares (OLS) linear regression scatter plots evaluating the relationship between maternal BMI (kg/m^2^) and raw circulating concentrations of **(A)** VASN (pg/mL), **(B)** PlGF (pg/mL), **(C)** AGT (pg/mL), and **(D)** sFlt-1 (pg/mL), alongside the **(E)** AGT/VASN and **(F)** sFlt-1/PlGF ratios within the severe preeclampsia (sPE) cohort (*n* = 43 complete BMI pairs; DFn, DFd = 1, 41). Open circles denote individual patients, solid black lines indicate linear regression fits, and dashed curves represent 95% confidence bands. Inset boxes display *F*-statistics, *R*^2^, and *P*-values confirming the absence of significant correlation with BMI (*P* > 0.08 across all panels).
