## Supplementary Figure S3 for "Complementary Vascular and Angiogenic Biomarker Pathways in Early- and Late-Onset Severe Preeclampsia: A Prospective Case-Control Comparison of Angiotensinogen/Vasorin and sFlt-1/PlGF"

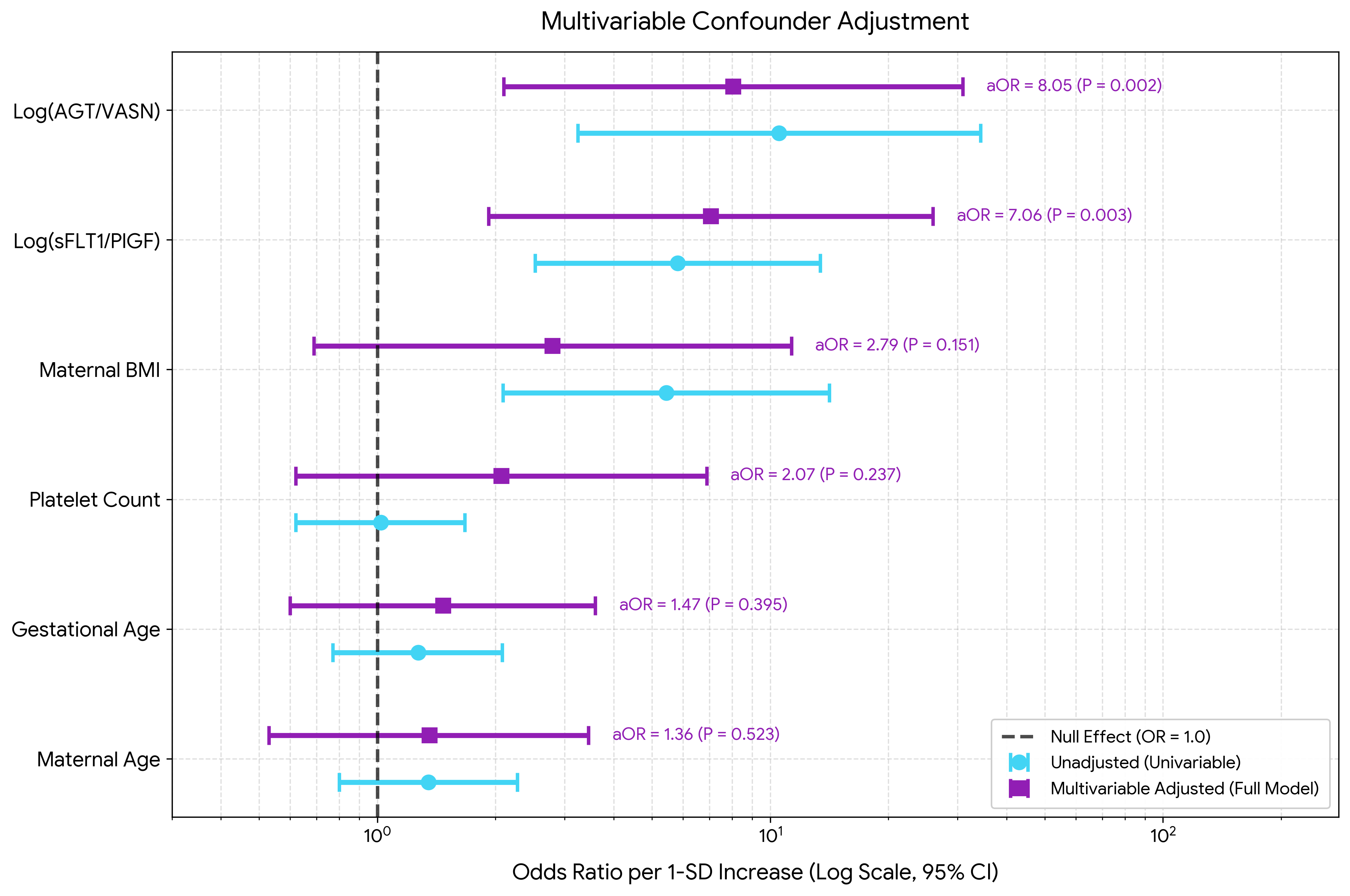

**Supplementary Figure S3. Multivariable confounder adjustment comparing unadjusted and clinical covariate-adjusted odds ratios.** Forest plot displaying univariable unadjusted odds ratios (cyan circles) versus multivariable-adjusted odds ratios (aOR, purple squares) per 1-standard deviation (1-SD) increase on a logarithmic x-axis (*n* = 68 complete-case participants across all biomarkers and clinical covariates). The multivariable logistic regression model simultaneously adjusts log_10_(AGT/VASN) and log_10_(sFlt-1/PlGF) for maternal BMI, platelet count, gestational age at sampling, and maternal age. Horizontal error bars indicate 95% confidence intervals, and the vertical dashed line denotes the null effect (OR = 1.0). Both log_10_(AGT/VASN) (aOR = 8.05, *P* = 0.002) and log_10_(sFlt-1/PlGF) (aOR = 7.06, *P* = 0.003) remain independently associated with sPE, whereas maternal BMI loses statistical significance upon adjustment (aOR = 2.79, *P* = 0.151).
