## Supplementary Figure S4 for "Complementary Vascular and Angiogenic Biomarker Pathways in Early- and Late-Onset Severe Preeclampsia: A Prospective Case-Control Comparison of Angiotensinogen/Vasorin and sFlt-1/PlGF"

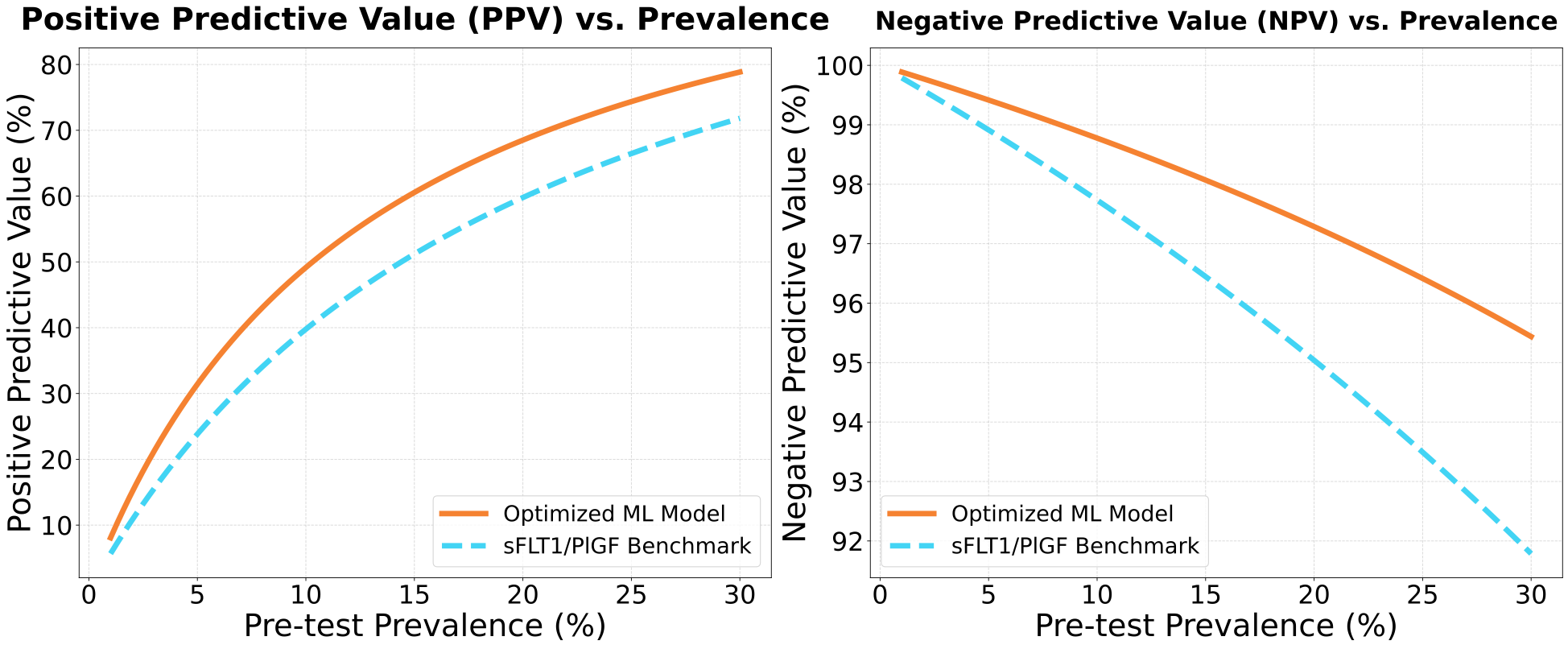

**Supplementary Figure S4. Prevalence sensitivity simulation of positive and negative predictive values.** Bayes-calibrated continuous sensitivity curves modeling **(Left)** Positive Predictive Value (PPV, %) and **(Right)** Negative Predictive Value (NPV, %) across pre-test clinical disease prevalences ranging from 1% to 30%. Curves are derived from optimal Youden’s Index operating sensitivities and specificities comparing the optimized machine learning model (solid orange) against the univariable sFlt-1/PlGF benchmark (dashed cyan).
