## Supplementary Figure S5 for "Complementary Vascular and Angiogenic Biomarker Pathways in Early- and Late-Onset Severe Preeclampsia: A Prospective Case-Control Comparison of Angiotensinogen/Vasorin and sFlt-1/PlGF"

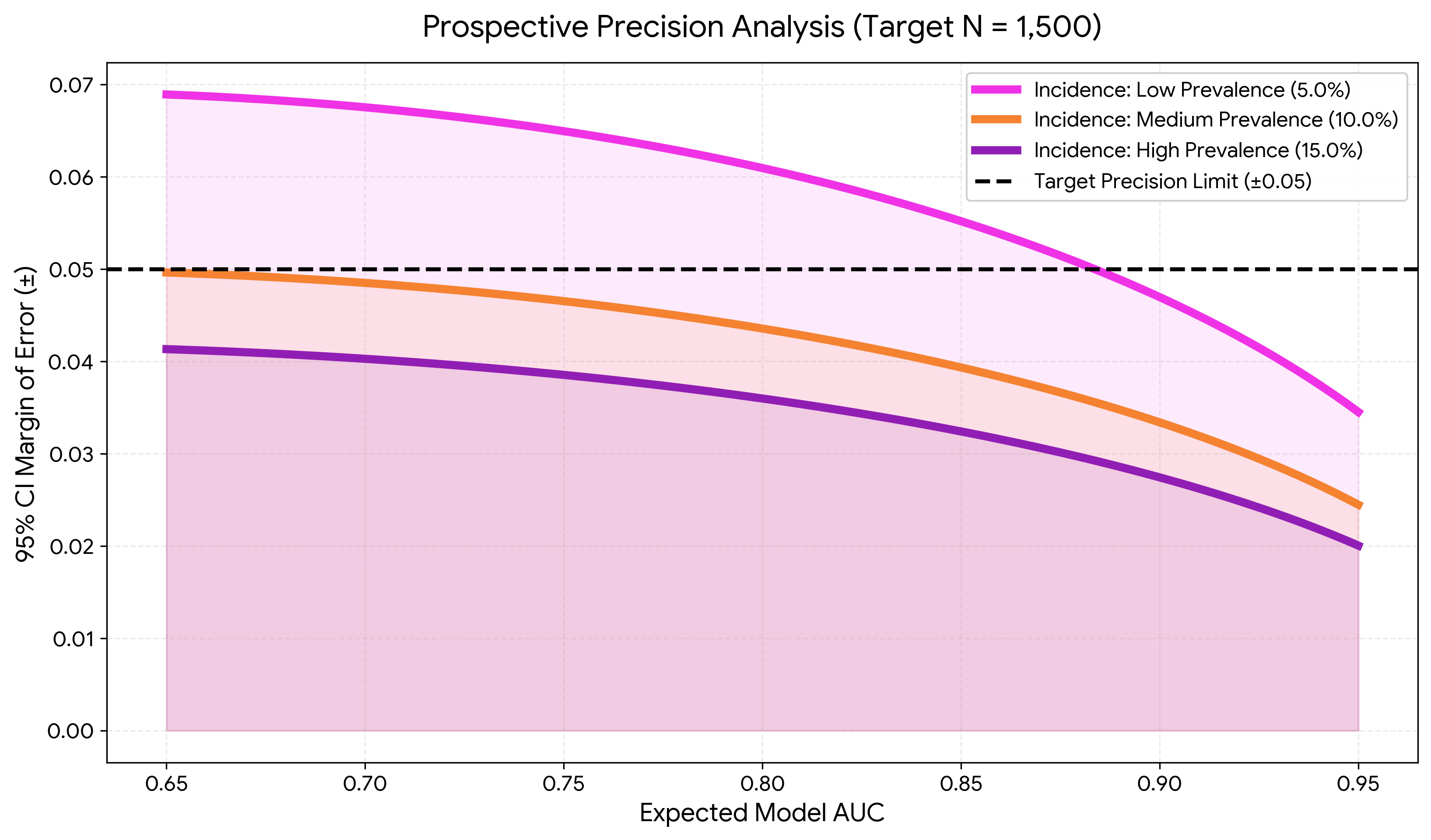

**Supplementary Figure S5. Prospective cohort statistical precision analysis as a function of expected AUC and disease incidence.** Hanley and McNeil standard error precision curves modeling the expected 95% confidence interval margin of error (±) across candidate prospective AUC values (0.65–0.95) for a target prospective validation cohort of *N* = 1,500 pregnant participants. Curves depict precision profiles under low (5.0%, magenta), medium (10.0%, orange), and high (15.0%, purple) preeclampsia incidence scenarios relative to a target precision ceiling of ±0.05 (horizontal black dashed line).
